# Investigating the associations between renin-angiotensin system drugs and COVID-19 outcomes in over 6 million antihypertensive users from England and Wales

**DOI:** 10.64898/2026.12.03.26369562

**Authors:** Venexia Walker, Tom Palmer, Hoda Abbasizanjani, David Moreno Martos, Clea Du Toit, Raymond Carragher, Sam Hollings, Huan Wang, Sandosh Padmanabhan, Daniel R. Morales, Spiros Denaxas, Amanj Kurdi, Marion Bennie, Tanja Muller, Richard Martin, John Macleod, Rupert Payne, Ashley Akbari, Neil M. Davies, Jonathan A. C. Sterne, the British Heart Foundation Data Science Centre (Health Data Research UK) CVD-COVID-UK/COVID-IMPACT Consortium and the Longitudinal Health and Wellbeing and Data and Connectivity UK COVID-19 National Core Studies

## Abstract

**Objectives:** To investigate the effect of renin-angiotensin system drugs, such as angiotensin converting enzyme inhibitors (ACEi) and angiotensin-II receptor blockers (ARBs), on COVID-19 outcomes.

**Design:** Observational cohort studies conducted separately in England and Wales and combined using an inverse variance weighted meta-analysis.

**Setting:** NHS England Secure Data Environment and the SAIL Databank.

**Participants:** Adult antihypertensive users prescribed medication up to six months prior to the start of the pandemic in England (N=5,623,064) and Wales (N=445,806).

**Interventions:** ACEi and ARBs (combined as ‘renin-angiotensin system drugs’ and individually) versus other antihypertensives

**Primary and secondary outcome measures:** COVID-19 diagnosis, hospitalisation, intensive care unit admission, non-invasive ventilation, invasive (mechanical) ventilation and death between 1^st^ January 2020 to 31^st^ December 2020.

**Results:** Patients prescribed renin-angiotensin system drugs, were at lower risk of COVID-19 diagnosis (OR: 0.88, 95% CI: 0.87 to 0.89); hospitalisation (OR: 0.80, 95% CI: 0.79 to 0.81); admission to ICU (OR: 0.87, 95% CI: 0.84 to 0.91); non-invasive ventilation (OR: 0.83, 95% CI: 0.80 to 0.86); invasive (mechanical) ventilation (OR: 0.86, 95% CI: 0.82 to 0.91); and death with COVID-19 (OR: 0.73, 95% CI: 0.71 to 0.74). These differences persisted when we restricted the cohort to new users, stratified by ethnic group, and removed patients with contraindications.

**Conclusions:** Patients prescribed renin-angiotensin system drugs had better COVID-19 outcomes. This included fewer ventilation outcomes, such as non-invasive ventilation and invasive (mechanical) ventilation, that have not been studied before. These results support continued use of renin-angiotensin system drugs in people with hypertension, especially given the continued impact of COVID-19 on public health.

**STRENGTHS AND LIMITATIONS:**

- We used large, linked electronic health record datasets from England and Wales, enabling the inclusion of a substantial population of over 6 million people with linkage of primary care, hospital, critical care, prescribing, laboratory testing and mortality data.
- We applied consistent definitions of antihypertensive medication exposure and COVID-19 outcomes and across both datasets, facilitating comparability between England and Wales.
- We adjusted for a wide range of potential confounders using multivariable logistic regression and propensity score methods, with robust standard errors to account for clustering by general practice.
- We used subgroup analyses, including new users and patients without severe comorbidities, to explore potential sources of confounding and assess the robustness of the analytical approach.
- Exposure was determined from prescribing records before follow-up, meaning that subsequent changes in antihypertensive treatment were not captured. Additionally, missing covariate data were imputed using age- and sex-specific median or modal values, which may not fully account for differences between individuals.

## INTRODUCTION

Angiotensin converting enzyme 2 (ACE2), a multifunctional protein of the renin-angiotensin-aldosterone system, is the receptor through which syndrome coronavirus 2 (SARS-CoV2) enters host cells. ACE2 is considered to be the physiological counterbalance to angiotensin converting enzyme (ACE), providing homeostatic regulation of angiotensin II by simultaneously degrading it and producing the tissue-protective angiotensin (1-7). Experimental findings suggest that the renin-angiotensin system drugs, such as angiotensin converting enzyme inhibitors (ACEi) and angiotensin-II receptor blockers (ARBs), may upregulate ACE2, making it more available as a receptor for SARS-CoV-2 binding. This may lead to an increased risk of Coronavirus disease 2019 (COVID-19) in patients on ACEi therapy. On the other hand, ARBs have been suggested to have therapeutic benefit in COVID-19, because angiotensin II type 1 receptor (AT1R) blockade with ARBs leads to upregulation of the cardiovascular protective arm of the renin-angiotensin-aldosterone system, with increased Ang-(1-7) protecting against lung, cardiac and vascular damage. (1–4)

Several studies, including two randomized trials and a meta-analysis, have estimated associations of renin-angiotensin system drugs with COVID-19 diagnosis, hospitalisation, intensive care unit (ICU) admission and death. (5–9) However, few studies have investigated whether these drugs are associated with receipt of non-invasive ventilation and invasive (mechanical) ventilation among patients hospitalised with COVID-19. (10) In part, this has been due to relatively small numbers of patients using renin-angiotensin system drugs and the rarity of COVID-19 ventilation outcomes in the studies reported to date.

We analysed data within the NHS England Secure Data Environment service for England and the Secure Anonymised Information Linkage (SAIL) Databank for Wales, which include data on most of the population of England and Wales. We examined associations of renin-angiotensin system drugs, compared with other antihypertensive drugs, with COVID-19 diagnosis, hospitalisation, ICU admission, and death. We also examined associations of renin-angiotensin system drugs, compared with other antihypertensive drugs, with non-invasive and invasive (mechanical) ventilation among patients hospitalised with COVID-19.

## METHODS

### Study design and data sources

Our study used the NHS England Secure Data Environment (NHSE SDE) service for England and the SAIL Databank for Wales to access linked electronic health records, via the BHF Data Science Centre’s CVD-COVID-UK/COVID-IMPACT Consortium. (11,12) The NHSE SDE includes primary care data (General Practice Extraction Service data for Pandemic Planning and Research (GDPPR)) from 98% of general practices linked at individual level to Hospital Episode Statistics (HES) admitted patient care (APC), HES critical care (CC), Secondary Uses Service (SUS), COVID-19 laboratory testing data (SGSS), COVID-19 Hospitalisation in England Surveillance System (CHESS), national community drug dispensing data (NHS Business Services Authority (BSA) Dispensed Medicines from 2018), and the death registry. (11) The SAIL Databank includes data from primary care, hospital admissions, mortality registers, COVID-19 test results, community dispensing, and critical care. (13)

We present main findings for six COVID-19 outcomes based on previous work by Thygesen et al. (14) COVID-19 diagnosis was defined by a positive test in SGSS, a SNOMED CT code in primary care, any record in CHESS or an ICD-10 code in any position in HES APC or SUS or the death registry. COVID-19 hospitalization was defined by a record in CHESS or an ICD-10 code in any position in HES APC or SUS. Admission to ICU with COVID-19, non-invasive ventilation with COVID-19, and invasive (mechanical) ventilation with COVID-19 were defined using proprietary fields from HES-CC and CHESS, in addition to OPCS-4 procedure codes. Death with COVID-19 was defined by an ICD-10 code (including suspected COVID-19) in any position in the death registry, death within 28 days of the first recorded COVID-19 event (positive test in SGSS or COVID-19 diagnosis or hospitalization as defined above), or a COVID-19 hospitalization with a discharge method or discharge destination denoting death.

We defined three treatment groups using British National Formulary (BNF) categories: ARBs, ACEi, and other antihypertensives (**Table 1**). (10) We compared patients prescribed renin-angiotensin system drugs with or without other antihypertensives up to six months before the pandemic started against patients prescribed other antihypertensives without renin-angiotensin system drugs. We considered three renin-angiotensin system drug groups: (i) patients prescribed renin-angiotensin system drugs (i.e., either ACEi or ARBs), (ii) patients prescribed ACEi only, and (iii) patients prescribed ARBs only. We also compared patients prescribed renin-angiotensin system drug monotherapy against patients prescribed other antihypertensives without renin-angiotensin system drugs.

**Table 1:** Exposure definition.

| **Exposure** | **BNF Term** | **BNF Code** |
|---|---|---|
| ARBs | ARBs | 0205052 |
| ACEi | ACEi | 0205051 |
| Other antihypertensives | Aliskiren | 0205053A0 |
|  | Alpha blockers | 020504 |
|  | Beta blockers | 0204, excluding 0204000R0 and 0204000Q0 |
|  | Calcium channel blockers | 020602 |
|  | Centrally acting antihypertensives | 020502, excluding 0205020G and 0205052AE |
|  | Potassium sparing diuretics | 020203 |
|  | Thiazide diuretics | 020201 |
|  | Vasodilator antihypertensives | 020501 |

Covariates identified as potential confounders included age; sex; ethnic group; body mass index; smoking status; alcohol consumption; socioeconomic status; type 2 diabetes; pregnancy; systolic blood pressure; consultation rate; number of regular medications; regular receipt of proton pump inhibitors; regular receipt of non-steroidal anti-inflammatory drugs (NSAIDs); regular receipt of other immunosuppressants; regular receipt of antiplatelet agents; regular receipt of oral anticoagulants; regular receipt of lipid-regulating drugs; regular receipt of insulin; regular receipt of sulphonylurea; regular receipt of metformin; regular receipt of other diabetes medication; mean age of patients with the individual’s GP practice (practice age); and number of patients recorded at the individual’s GP practice (practice size) (**Supplementary Table 1**).

### Study population

We included all men and women, aged 18 years or older, registered with a general practice and diagnosed with hypertension in their primary care record on 1^st^ January 2020. Additionally, people had to be exposed to ARBs, ACEi, or another antihypertensive between 1^st^ July 2019 and 31^st^ December 2019. We excluded patients if they were exposed to both ACEi and ARBs between 1^st^ July 2019 and 31^st^ December 2019 or, in England, if they had records from multiple practices in GDPPR.

Exposure was defined as three prescriptions of the same drug class between 1^st^ July 2019 and 31^st^ December 2019 or two prescriptions of the same drug class between 1^st^ October 2019 and 31^st^ December 2019. This definition was used on the basis that these patients were likely to be actively using antihypertensive medications on 1^st^ January 2020 (i.e., at the start of the pandemic when follow-up for this study began). Patients who received a prescription for a drug of interest but less than three prescriptions of the same drug class between 1^st^ July 2019 and 31^st^ December 2019 or less than two prescriptions of the same drug class between 1^st^ October 2019 and 31^st^ December 2019 were considered unexposed. Changes to antihypertensive medication from 1^st^ January 2020 onwards (index date), i.e. once follow-up began, were not accounted for in this study.

Follow-up for the study started on 1^st^ January 2020 and ended at the earliest of: an outcome of interest; death not due to COVID-19; or end of the study (31^st^ December 2020), which was chosen to mitigate a potential confounding effect of vaccination.

### Statistical analyses

We conducted four logistic regression analyses that used different sets of potential confounders: no adjustment, adjustment for age and sex only, adjustment for all covariates (see: Covariates), and adjustment for all covariates including a propensity score. We constructed the propensity scores using logistic regression for each exposure on the covariates listed previously (see: Covariates). To determine the covariates to include in the score for that exposure, we applied a backwards stepwise procedure with p value threshold 0.2. We checked whether there were sufficient outcome events among patients within extreme propensity score strata (0.01, 0.05, 0.10, 0.90, 0.95, 0.99 centiles) for both the exposed and unexposed groups, and excluded strata with fewer than five outcome events in either group. The final multivariable logistic regression model for the propensity score analyses therefore included an indicator variable for the exposure, the propensity score, which was modelled using a cubic spline and consisted of the covariates selected from the backwards stepwise procedure, and the covariates that comprised the propensity score. All analyses used robust standard errors to allow for clustering by practice. Missing values for numeric variables were set to the median value within strata defined by sex and five-year age groups. Similarly, missing values for categorical variables were set to the most common value within the strata. Analyses were conducted separately in the NHSE SDE and SAIL databank and combined using an inverse variance weighted meta-analysis. (15)

We repeated the analyses comparing patients prescribed renin-angiotensin system drugs with and without other antihypertensive drugs against patients prescribed other antihypertensive without renin-angiotensin system drugs in three subgroups. Firstly, a subgroup of new users (patients who initiated antihypertensive therapy on or after 1^st^ July 2019), which removes prevalent users and should have better capture of the pretreatment variables used as covariates. (16) Secondly, ethnicity subgroups (defined as White ethnic groups / Black or Black British ethnicity / all other ethnicities (i.e., Asian or Asian British, Mixed, Other Ethnic Groups, and Unknown)) to account for the fact that ethnicity influences choice of antihypertensives. Finally, a subgroup of patients without severe comorbidities (defined as patients with a SNOMED CT code indicating heart failure or renal impairment in primary care or an eGFR measurement less than 60 mL/min/1.73m^2^) to account for the fact that these conditions influence the choice of antihypertensives.

### Code availability

The study protocol was established before study commencement and uploaded to GitHub. Amendments to the protocol are listed in **Supplementary Text 1**. The protocol, plus all analysis code and code lists used for these analyses, are available from GitHub: https://github.com/BHFDSC/CCU001_01_activity.

## RESULTS

### Patient characteristics

In England, the cohort included 5,623,064 people (2,856,596 [50.8%] female and 2,766,469 [49.2%] male; median [IQR] age, 71 [62 to 79] years), 2,545,717 of whom were exposed to ACEi and 1,313,929 of whom were exposed to ARBs, with or without other antihypertensives. In Wales, the cohort included 445,806 people (218,829 [49.1%] female and 226,977 [50.9%] male; median [IQR] age, 70 [60 to 78] years), 214,086 of whom were exposed to ACEi and 84,074 of whom were exposed to ARBs, with or without other antihypertensives. In both nations, 91.4% were exposed to antihypertensives for more than a year before the study started (**Table 2**). Patient characteristics by exposure for England and Wales are presented in **Supplementary Tables 2 and 3**, respectively.

**Table 2:**
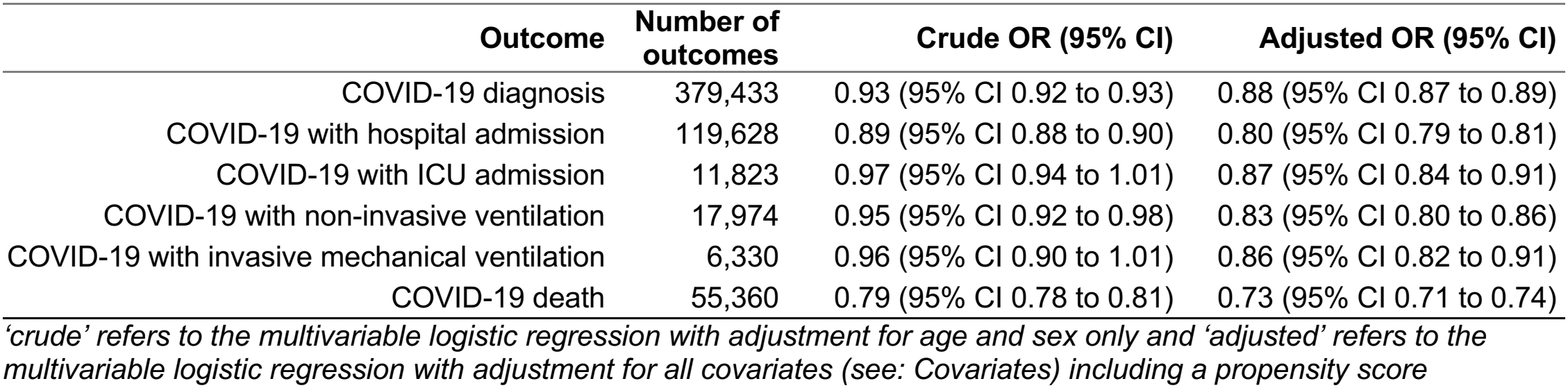
Patient characteristics by nation.

| **Outcome** | **Number of outcomes** | **Crude OR (95% CI)** | **Adjusted OR (95% CI)** |
|---|---|---|---|
| COVID-19 diagnosis | 379,433 | 0.93 (95% CI 0.92 to 0.93) | 0.88 (95% CI 0.87 to 0.89) |
| COVID-19 with hospital admission | 119,628 | 0.89 (95% CI 0.88 to 0.90) | 0.80 (95% CI 0.79 to 0.81) |
| COVID-19 with ICU admission | 11,823 | 0.97 (95% CI 0.94 to 1.01) | 0.87 (95% CI 0.84 to 0.91) |
| COVID-19 with non-invasive ventilation | 17,974 | 0.95 (95% CI 0.92 to 0.98) | 0.83 (95% CI 0.80 to 0.86) |
| COVID-19 with invasive mechanical ventilation | 6,330 | 0.96 (95% CI 0.90 to 1.01) | 0.86 (95% CI 0.82 to 0.91) |
| COVID-19 death | 55,360 | 0.79 (95% CI 0.78 to 0.81) | 0.73 (95% CI 0.71 to 0.74) |

*‘crude’ refers to the multivariable logistic regression with adjustment for age and sex only and ‘adjusted’ refers to the multivariable logistic regression with adjustment for all covariates (see: Covariates) including a propensity score*

**Table 3:** Meta-analysis of estimated odds ratios (OR) and 95% confidence intervals (CIs) from England and Wales for COVID-19 outcomes using data from patients prescribed renin-angiotensin system drugs with or without other antihypertensive drugs (4,157,806 patients) versus other antihypertensive without renin-angiotensin system drugs (1,911,064 patients)

| **Outcome** | **Number of outcomes** | **Crude OR (95% CI)** | **Adjusted OR (95% CI)** |
|---|---|---|---|
| COVID-19 diagnosis | 379,433 | 0.93 (95% CI 0.92 to 0.93) | 0.88 (95% CI 0.87 to 0.89) |
| COVID-19 with hospital admission | 119,628 | 0.89 (95% CI 0.88 to 0.90) | 0.80 (95% CI 0.79 to 0.81) |
| COVID-19 with ICU admission | 11,823 | 0.97 (95% CI 0.94 to 1.01) | 0.87 (95% CI 0.84 to 0.91) |
| COVID-19 with non-invasive ventilation | 17,974 | 0.95 (95% CI 0.92 to 0.98) | 0.83 (95% CI 0.80 to 0.86) |
| COVID-19 with invasive mechanical ventilation | 6,330 | 0.96 (95% CI 0.90 to 1.01) | 0.86 (95% CI 0.82 to 0.91) |
| COVID-19 death | 55,360 | 0.79 (95% CI 0.78 to 0.81) | 0.73 (95% CI 0.71 to 0.74) |

*‘crude’ refers to the multivariable logistic regression with adjustment for age and sex only and ‘adjusted’ refers to the multivariable logistic regression with adjustment for all covariates (see: Covariates) including a propensity score*

### Primary analyses

#### Primary comparison

Use of renin-angiotensin system drugs with or without other antihypertensive drug was associated with lower odds of all COVID-19 outcomes compared with other antihypertensive drugs without renin-angiotensin system drugs (**Table 3**). In crude analyses, the odds ratio for COVID-19 diagnosis was 0.93 (95% CI 0.92-0.93), for COVID-19 hospital admission was 0.89 (95% CI 0.88-0.90), for ICU admission was 0.97 (95% CI 0.94-1.01), for non-invasive ventilation was 0.95 (95% CI 0.92-0.98), for invasive mechanical ventilation was 0.96 (95% CI 0.90-1.01), and for COVID-19 death was 0.79 (95% CI 0.78-0.81). After adjustment for measured confounders, the odds ratio for COVID-19 diagnosis was 0.88 (95% CI 0.87-0.89), for hospital admission was 0.80 (95% CI 0.79-0.81), for ICU admission was 0.87 (95% CI 0.84-0.91), for non-invasive ventilation was 0.83 (95% CI 0.80-0.86), for invasive mechanical ventilation was 0.86 (95% CI 0.82-0.91), and for COVID-19 death was 0.73 (95% CI 0.71-0.74). Adjustment moved all estimates further from the null, and confidence intervals excluded the null value for all adjusted outcomes.

#### Other comparisons

The results for renin-angiotensin system drugs with other antihypertensive drugs, compared with other antihypertensive monotherapy, were mostly consistent (**Supplementary Figures 1-3**). As were the results for renin-angiotensin system drugs without other antihypertensive drugs, compared with other antihypertensive monotherapy (**Supplementary Figures 4-6**). For example, after adjustment, patients prescribed ACEis and any other antihypertensive drugs versus other antihypertensive monotherapy were less likely to have COVID-19 requiring invasive mechanical ventilation (OR: 0.83; 95% CI: 0.78 to 0.88). Similarly, patients prescribed ARBs and any other antihypertensive drugs versus other antihypertensive monotherapy were also less likely to have COVID-19 requiring invasive mechanical ventilation (OR: 0.93; 95% CI: 0.87 to 1.00).

Patients prescribed ACEi were less likely to have adverse COVID-19 outcomes than those prescribed ARBs when directly compared (**Supplementary Figures 7**). For example, the OR for ICU admission for ACEi with other antihypertensives compared with ARBs with other antihypertensives was 0.89 (95% CI: 0.85 to 0.93; extensively adjusted logistic regression with propensity scores).

### Subgroup analyses

#### New users

Due to the small number of new initiators during the study period (N = 54,432 including 42,163 people from England), this analysis could only be performed in England and confidence intervals were wide for the rarer outcomes, such as COVID-19 requiring ICU admission or ventilation. For the more common outcomes, namely COVID-19 diagnosis, hospitalisation, and death, estimated odds ratios attenuated when restricted to new users but still provided evidence to support a protective effect of renin-angiotensin system drugs (**Supplementary Figure 8**).

#### Ethnicity

Over 87.6% of the study sample belong to the ‘White’ ethnic group, so the effect estimates for this group were near identical to the main analysis (**Supplementary Figure 9**). Effect estimates for the ‘Black or Black British’ (England only) and ‘all other ethnicities’ were modestly attenuated (**Supplementary Figures 10 and 11**). For instance, the odds ratio from the extensively adjusted logistic regression with propensity scores for COVID-19 diagnosis was 0.88 (95% CI: 0.87 to 0.88) in the main analysis but reduced to 0.93 (95% CI: 0.89 to 0.96) when the sample was restricted to ‘Black or Black British’.

#### Patients without severe comorbidities

Estimates from the analysis restricted to patients without severe comorbidities were consistent with the main analysis (**Supplementary Figure 12**). For example, the odds ratio from the extensively adjusted logistic regression with propensity scores for COVID-19 hospital admission was 0.80 (95% CI: 0.79 to 0.81) in the main analysis and 0.83 (95% CI: 0.82 to 0.85) after excluding patients with severe comorbidities.

## DISCUSSION

In this cohort of over 6 million antihypertensive drug users, patients prescribed renin-angiotensin system drugs, were at lower risk of COVID-19 diagnosis; unplanned hospitalisation with confirmed COVID-19; admission to ICU with confirmed COVID-19; non-invasive ventilation with confirmed COVID-19; invasive (mechanical) ventilation with confirmed COVID-19; and death with COVID-19. Results were consistent in logistic regression with and without adjustment for propensity scores. These differences persisted when we restricted the cohort to new users, considered ethnicity subgroups, and removed patients with contraindications. Direct comparison of the two renin-angiotensin system drug classes suggests that patients prescribed ACEi may may have lower rates of adverse outcomes than those prescribed ARBs, except for death with COVID-19.

Several previous studies have investigated the effects of renin-angiotensin system drugs on COVID-19 outcomes following initial concerns about potentially adverse effects of these medications. (5–7) Our results are consistent, but more precise than the results from a systematic review and meta-analysis of almost 30,000 patients, performed in August 2020. This review found “evidence of beneficial effects of chronic ACEi/ARB use especially in hypertensive cohort with COVID-19”, in line with the results presented here. (5) In addition, a number of randomised controlled trials have reported results related to renin-angiotensin system drugs and COVID-19 outcomes to date. (8,9) These include the BRACE CORONA (Blockers of Angiotensin Receptor and Angiotensin-Converting Enzyme inhibitors suspension in hospitalised patients with coronavirus infection) trial of 659 patients in Brazil, which found limited evidence to support a difference in the number of days alive and not in hospital between those who continued and discontinued their renin-angiotensin system drugs at hospitalisation. (8)

This study has limitations. Like all observational studies, observed associations could arise because of uncontrolled confounding. We adjusted for multiple potential cofounders in our multivariable logistic regression analyses, with and without propensity scores, but residual confounding may remain. Immortal time bias may also be present in this analysis due to the inclusion of prevalent cases. We repeated the analysis with the cohort restricted to new users to address this concern and found consistent results with our main analysis. In addition, it is possible that some patients will have been prescribed different medications once follow-up for this study began, which we have not accounted for. A further concern is changes in prescribing patterns over time. For example, a drug scare may push GPs towards prescribing alternative therapies for high-risk patients, introducing bias. Similarly, any hierarchy of treatments will mean some drugs are more common among high-risk patients. We have used a broad comparator group consisting of all other antihypertensives. Selection bias could affect our results if the factors associated with selection into the study are also related to the outcome. However, because we have data from the full population this selection is unlikely to explain our results. Some antihypertensive drugs have other indications and prescriptions are not directly linked to an indication in the data. We required people to have a coded diagnosis of hypertension prior to the study start date as a proxy for indication, but it is possible that some people were receiving their antihypertensive prescription for another condition. Finally, we observed a large amount of missingness (62%) for systolic blood pressure readings in England. This is likely due to the restricted temporal coverage of GDPPR, which only includes measurements recorded in the two years preceding extraction. (17) Missing values for systolic blood pressure readings were set to the median value within strata defined by sex and five-year age groups to preserve the sample size.

In conclusion, based on data from over 6.1 million antihypertensive users in England and Wales, patients prescribed renin-angiotensin system drugs had lower risk of COVID-19 outcomes, including diagnosis, hospitalization, and death, when compared against other antihypertensive drugs. These results support continued use of renin-angiotensin system drugs in people with hypertension, especially given the continued impact of COVID-19 on public health.

## Data Availability

The data used in this study are available in the SAIL Databank at Swansea University, Swansea, UK, but as restrictions apply they are not publicly available. All proposals to use SAIL data are subject to review by an independent Information Governance Review Panel (IGRP). Before any data can be accessed, approval must be given by the IGRP. The IGRP gives careful consideration to each project to ensure proper and appropriate use of SAIL data. When access has been granted, it is gained through a privacy protecting safe haven and remote access system referred to as the SAIL Gateway. SAIL has established an application process to be followed by anyone who would like to access data via SAIL at https://www.saildatabank.com/application-process.
The data used in this study are available in NHS England's Secure Data Environment (SDE) service for England, but as restrictions apply they are not publicly available (https://digital.nhs.uk/services/secure-data-environment-service). The CVD-COVID-UK/COVID-IMPACT programme led by the BHF Data Science Centre (https://bhfdatasciencecentre.org/) received approval to access data in NHS England's SDE service for England from the Independent Group Advising on the Release of Data (IGARD) (https://digital.nhs.uk/about-nhs-digital/corporate-information-and-documents/independent-group-advising-on-the-release-of-data) via an application made in the Data Access Request Service (DARS) Online system (ref. DARS-NIC-381078-Y9C5K) (https://digital.nhs.uk/services/data-access-request-service-dars/dars-products-and-services). The CVD-COVID-UK/COVID-IMPACT Approvals & Oversight Board (https://bhfdatasciencecentre.org/areas/cvd-covid-uk-covid-impact/) subsequently granted approval to this project to access the data within NHS England's SDE service for England and the Secure Anonymised Information Linkage (SAIL) Databank. The de-identified data used in this study were made available to accredited researchers only. Those wishing to gain access to the data should contact in the first instance.

## ACKNOWLEDGEMENTS

This work is carried out with the support of the BHF Data Science Centre led by HDR UK (BHF Grant no. SP/19/3/34678). This study makes use of de-identified data held in the SAIL Databank and NHS England’s Secure Data Environment service for England and made available via the BHF Data Science Centre’s CVD-COVID-UK/COVID-IMPACT consortium. This work uses data provided by patients and collected by the NHS as part of their care and support. We would also like to acknowledge all data providers who make health relevant data available for research.

This study makes use of anonymised data held in the Secure Anonymised Information Linkage (SAIL) Databank. This work uses data provided by patients and collected by the NHS as part of their care and support. We would also like to acknowledge all data providers who make anonymised data available for research. We wish to acknowledge the collaborative partnership that enabled acquisition and access to the de-identified data, which led to this output. The collaboration was led by the Swansea University Health Data Research UK team under the direction of the Welsh Government Technical Advisory Cell (TAC) and includes the following groups and organisations: the SAIL Databank, Administrative Data Research (ADR) Wales, Digital Health and Care Wales (DHCW), Public Health Wales, NHS Shared Services Partnership (NWSSP) and the Welsh Ambulance Service Trust (WAST). All research conducted has been completed under the permission and approval of the SAIL independent Information Governance Review Panel (IGRP) project number 0911.

## AVAILABILITY OF DATA AND MATERIALS

The data used in this study are available in the SAIL Databank at Swansea University, Swansea, UK, but as restrictions apply they are not publicly available. All proposals to use SAIL data are subject to review by an independent Information Governance Review Panel (IGRP). Before any data can be accessed, approval must be given by the IGRP. The IGRP gives careful consideration to each project to ensure proper and appropriate use of SAIL data. When access has been granted, it is gained through a privacy protecting safe haven and remote access system referred to as the SAIL Gateway. SAIL has established an application process to be followed by anyone who would like to access data via SAIL at https://www.saildatabank.com/application-process.

The data used in this study are available in NHS England’s Secure Data Environment (SDE) service for England, but as restrictions apply they are not publicly available (https://digital.nhs.uk/services/secure-data-environment-service). The CVD-COVID-UK/COVID-IMPACT programme led by the BHF Data Science Centre (https://bhfdatasciencecentre.org/) received approval to access data in NHS England’s SDE service for England from the Independent Group Advising on the Release of Data (IGARD) (https://digital.nhs.uk/about-nhs-digital/corporate-information-and-documents/independent-group-advising-on-the-release-of-data) via an application made in the Data Access Request Service (DARS) Online system (ref. DARS-NIC-381078-Y9C5K) (https://digital.nhs.uk/services/data-access-request-service-dars/dars-products-and-services). The CVD-COVID-UK/COVID-IMPACT Approvals & Oversight Board (https://bhfdatasciencecentre.org/areas/cvd-covid-uk-covid-impact/) subsequently granted approval to this project to access the data within NHS England’s SDE service for England and the Secure Anonymised Information Linkage (SAIL) Databank. The de-identified data used in this study were made available to accredited researchers only. Those wishing to gain access to the data should contact in the first instance.

## ETHICS APPROVAL AND CONSENT TO PARTICIPATE

The North East -Newcastle and North Tyneside 2 research ethics committee provided ethical approval for the CVD-COVID-UK/COVID-IMPACT research programme (REC No 20/NE/0161) to access, within secure trusted research environments, unconsented, whole-population, de-identified data from electronic health records collected as part of patients’ routine healthcare.

## PATIENT AND PUBLIC INVOLVEMENT

This work was conducted as part of the National Core Study Longitudinal Health and Wellbeing, including the Convalescence Long COVID Study, which incorporated a patient advisory group. The corresponding author, Venexia Walker, previously met with members of this group to discuss the use of electronic health records for COVID-19 research and to obtain feedback on the acceptability and value of using routinely collected health data to address COVID-19 research questions. The patient advisory group did not contribute directly to the design, conduct, analysis, or reporting of this specific study.

## AUTHOR CONTRIBUTIONS

| **Contribution** | **Author(s)** |
|---|---|
| Conceptualisation | Jonathan Sterne, John Macleod, Neil Davies, Richard Martin, Rupert Payne, Tom Palmer, Venexia Walker |
| Methodology | Jonathan Sterne, Neil Davies, Tom Palmer, Venexia Walker |
| Software | Clea Du Toit, David Moreno Martos, Hoda Abbasizanjani, Raymond Carragher, Sam Hollings, Tom Palmer, Venexia Walker |
| Validation | Clea Du Toit, David Moreno Martos, Hoda Abbasizanjani, Raymond Carragher, Sam Hollings, Tom Palmer, Venexia Walker |
| Formal analysis | Clea Du Toit, David Moreno Martos, Hoda Abbasizanjani, Raymond Carragher, Venexia Walker |
| Investigation | Clea Du Toit, David Moreno Martos, Hoda Abbasizanjani, Raymond Carragher, Venexia Walker |
| Resources | Not applicable |
| Data Curation | Clea Du Toit, David Moreno Martos, Hoda Abbasizanjani, Raymond Carragher, Venexia Walker |
| Writing - Original Draft | Venexia Walker |
| Writing - Review & Editing | All authors |
| Visualisation | Venexia Walker |
| Supervision | Ashley Akbari, Huan Wang, Jonathan Sterne, John Macleod, Neil Davies, Richard Martin, Rupert Payne, Sandosh Padnababhan, Tom Palmer |
| Project administration | Jonathan Sterne, Venexia Walker |
| Funding acquisition | Jonathan Sterne |

