## Supplement for "Investigating the associations between renin-angiotensin system drugs and COVID-19 outcomes in over 6 million antihypertensive users from England and Wales"

### Supplementary Text 1: Protocol amendments

We have made the following amendments to the protocol:

- Scotland was excluded from the study as covariates could not be defined at index using the available data.
- Hypertension was required prior to 1 July 2019 for analyses performed in England.
- Plausible values were implemented for body mass index (between 10 and 80)
- Plausible values were implemented for systolic blood pressure (between 55 and 270).
- Alcohol consumption was recoded as ever/never as the continuous variable was >85% missing.
- Current pregnancy was defined as pregnancy codes recorded between 1 January 2019 and 1 July 2019.
- The following covariates could not be defined due to absence of relevant codes so were removed: care home residence; overall Cambridge Multimorbidity Score, plus all 37 individual morbidities; lymphocyte count; neutrophil count; record of a DNACPR; practice urban-rural location.
- Propensity scores were used to remove individuals outside of the common support.
- Instrumental variable analyses were removed due to extreme bias that led to implausible effect estimates.

### Supplementary Table 1: Covariate definitions

| Covariate | Description |
|---|---|
| Age | Defined on ‘2020-01-01’ using latest record from any relevant dataset. |
| Sex | Defined using latest record from any relevant dataset. |
| Ethnicity | Defined using latest record from any relevant dataset. |
| Body mass index | Defined using ‘BMIVAL_COD’ cluster from GDPPR cluster refset. Recorded ‘2009-07-01 <= date < 2019-07-01’. Most recent value used. Values less than 10 or over 80 removed. Value must be recorded when individual over 18. |
| Smoking status | Case defined using ‘LSMOK_COD’ cluster from GDPPR. Recorded ‘date < ‘2019-07-01’. |
| Alcohol consumption | Defined using ‘ALC_COD’ cluster from GDPPR where code indicates ‘observational entity’ and (‘day’ or ‘week’). Units for final variable are ‘units per week’ so codes for daily drinking are multiplied by seven. Recorded ‘date < ‘2019-07-01’. |
| Socioeconomic position | IMD decile from 2019. Note: LSOA recorded as ‘LSOA_code_2011’ in IMD file. Specified on protocol as ‘Socioeconomic position (patient-level area-based deprivation score, probably IMD)’ replaced with LSOA IMD due to data availability. |
| Type 2 diabetes | Case defined using ‘DMNONTYPE1_COD’ and ‘DMTYPE2_COD’ cluster from GDPPR cluster refset. Recorded ‘date < ‘2019-07-01’. Individual must be over 30 at the time of recording for codes from ‘DMNONTYPE1_COD’ cluster. |
| Pregnancy | Case defined using ‘C19PREG_COD’ cluster from GDPPR cluster refset. Recorded ‘2019-01-01 <= date < 2019-07-01’. |
| Systolic blood pressure | Defined using ‘BP_COD’ cluster from GDPPR cluster refset, filtered for codes containing (‘systolic’ OR ‘Systolic’) AND ‘observable entity’. Recorded ‘2016-07-01 <= date < 2019-07-01’. Unique values on a day are considered as one instance. Values must be between 55 and 270.Average of two most recent values. |
| Consultation rate | Defined as the number of distinct dates associated with a patient. Recorded ‘2019-01-01 <= date < 2019-07-01’. Specified in protocol as ‘Consultation rate calculated as the total number of GP surgery visits (face-to-face and/or telephone) in January 2019 to June 2019 inclusive’. |

| Covariate | Description |
| --- | --- |
| Number of regular medications | Defined using left 9 characters of BNF code. Multiple codes recorded on the same day count as one instance. Specified in protocol as ‘Total number of regular medications based on counts of unique drug substance (irrespective of quantity/brand/dose/formulation) issued twice since 1st October 2019 or three times since 1st July 2019.’. Must have received three or more prescriptions ‘2019-01-01 <= date < 2019-07-01’ or two or more prescriptions ‘2019-04-01 <= date < 2019-07-01’. |
| Regular receipt of proton pump inhibitors | Case defined using left BNF code = ‘010305’. Multiple codes recorded on the same day count as one instance. Must have received three or more prescriptions ‘2019-01-01 <= date < 2019-07-01’ or two or more prescriptions ‘2019-04-01 <= date < 2019-07-01’. |
| Regular receipt of NSAIDs | Case defined using left BNF code = ‘100101’. Multiple codes recorded on the same day count as one instance. Must have received three or more prescriptions ‘2019-01-01 <= date < 2019-07-01’ or two or more prescriptions ‘2019-04-01 <= date < 2019-07-01’. |
| Regular receipt of corticosteroids | Case defined using any of the following left BNF codes: ‘010502’, ‘060302’. Multiple codes recorded on the same day count as one instance. Must have received three or more prescriptions ‘2019-01-01 <= date < 2019-07-01’ or two or more prescriptions ‘2019-04-01 <= date < 2019-07-01’. |
| Regular receipt of other immunosuppressants | Case defined using any of the following left BNF codes: ‘010501’, ‘010503’, ‘0802’. Multiple codes recorded on the same day count as one instance. Must have received three or more prescriptions ‘2019-01-01 <= date < 2019-07-01’ or two or more prescriptions ‘2019-04-01 <= date < 2019-07-01’. |
| Regular receipt of antiplatelet agents | Case defined using left BNF code = ‘0209’. Multiple codes recorded on the same day count as one instance. Must have received three or more prescriptions ‘2019-01-01 <= date < 2019-07-01’ or two or more prescriptions ‘2019-04-01 <= date < 2019-07-01’. |
| Regular receipt of oral anticoagulants | Case defined using left BNF code = ‘020802’. Multiple codes recorded on the same day count as one instance. Must have received three or more prescriptions ‘2019-01-01 <= date < 2019-07-01’ or two or more prescriptions ‘2019-04-01 <= date < 2019-07-01’. |

| Covariate | Description |
| --- | --- |
| Regular receipt of lipid-regulating drugs | Case defined using left BNF code = ‘0212’. Multiple codes recorded on the same day count as one instance. Must have received three or more prescriptions ‘2019-01-01 <= date < 2019-07-01’ or two or more prescriptions ‘2019-04-01 <= date < 2019-07-01’. |
| Regular receipt of insulin | Case defined using left BNF code = ‘060101’. Multiple codes recorded on the same day count as one instance. Must have received three or more prescriptions ‘2019-01-01 <= date < 2019-07-01’ or two or more prescriptions ‘2019-04-01 <= date < 2019-07-01’. |
| Regular receipt of sulphonylurea | Case defined using left BNF code = ‘0601021’. Multiple codes recorded on the same day count as one instance. Must have received three or more prescriptions ‘2019-01-01 <= date < 2019-07-01’ or two or more prescriptions ‘2019-04-01 <= date < 2019-07-01’. |
| Regular receipt of metformin | Case defined using left BNF code = ‘0601022’. Multiple codes recorded on the same day count as one instance. Must have received three or more prescriptions ‘2019-01-01 <= date < 2019-07-01’ or two or more prescriptions ‘2019-04-01 <= date < 2019-07-01’. |
| Regular receipt of any other diabetes medication | Case defined using left BNF code = ‘0601023’. Multiple codes recorded on the same day count as one instance. Must have received three or more prescriptions ‘2019-01-01 <= date < 2019-07-01’ or two or more prescriptions ‘2019-04-01 <= date < 2019-07-01’. |
| Practice age | Defined as the average age of patients at each practice on date = ‘2020-01-01’ |
| Practice size | Defined as the number of distinct patients recorded at each practice. |

### Supplementary Table 2: Patient characteristics in England

| Characteristic | ACE | ACEOAH | OAH |
|---|---|---|---|
| N | 878053 | 1667664 | 1763418 |
| Eth., Missing (%) | 4852 (0.6) | 8514 (0.5) | 8815 (0.5) |
| Eth., Asian or Asian British (%) | 47627 (5.4) | 84402 (5.1) | 88837 (5.0) |
| Eth., Black or Black British (%) | 9510 (1.1) | 38995 (2.3) | 70527 (4.0) |
| Eth., Mixed (%) | 4339 (0.5) | 10318 (0.6) | 14974 (0.8) |
| Eth., Other Ethnic Groups (%) | 9128 (1.0) | 16675 (1.0) | 19745 (1.1) |
| Eth., Unknown (%) | 14060 (1.6) | 25018 (1.5) | 24865 (1.4) |
| Eth., White (%) | 788537 (89.8) | 1483742 (89.0) | 1535655 (87.1) |
| BMI, Mean (SD) [Missing] | 29.9 (6.3) [7.0%] | 30.4 (6.3) [6.6%] | 28.7 (5.9) [8.5%] |
| Ever smoker, Count (%) | 319759 (36.4) | 633102 (38.0) | 594618 (33.7) |
| Ever alcohol, Count (%) | 843054 (96.0) | 1611871 (96.7) | 1688831 (95.8) |
| Diabetes, Count (%) | 221076 (25.2) | 514088 (30.8) | 312026 (17.7) |
| Pregnancy, Count (%) | 151 (0.0) | 131 (0.0) | 998 (0.1) |
| SBP, Mean (SD) [Missing] | 136.8 (13.4) [62.6%] | 136.9 (14.2) [62.2%] | 137.5 (14.0) [63.1%] |
| Consultation rate, Mean (SD) | 9.2 (5.8) | 10.5 (6.8) | 10.1 (6.9) |
| Regular medicines, Mean (SD) | 3.9 (3.3) | 5.9 (3.8) | 4.6 (3.7) |
| PPIs, Count (%) | 200021 (22.8) | 480547 (28.8) | 480338 (27.2) |
| NSAIDs, Count (%) | 26003 (3.0) | 44857 (2.7) | 49156 (2.8) |
| Corticosteroids, Count (%) | 15236 (1.7) | 31174 (1.9) | 44902 (2.5) |
| Other immunosup., Count (%) | 9204 (1.0) | 18807 (1.1) | 21109 (1.2) |
| Antiplatelet agents, Count (%) | 107405 (12.2) | 415508 (24.9) | 290480 (16.5) |
| Oral anticoagulants, Count (%) | 33799 (3.8) | 185241 (11.1) | 173149 (9.8) |
| Lipid regulating drugs, Count (%) | 378881 (43.2) | 977993 (58.6) | 764103 (43.3) |
| Insulin, Count (%) | 23193 (2.6) | 61419 (3.7) | 27830 (1.6) |
| Sulphonylurea, Count (%) | 43291 (4.9) | 104415 (6.3) | 46724 (2.6) |
| Metformin, Count (%) | 135153 (15.4) | 316950 (19.0) | 142410 (8.1) |
| Other diabetic drugs, Count (%) | 64767 (7.4) | 143682 (8.6) | 64685 (3.7) |
| Heart failure, Count (%) | 14140 (1.6) | 100880 (6.0) | 65865 (3.7) |
| Renal impairment, Count (%) | 176586 (20.1) | 471066 (28.2) | 476563 (27.0) |
| IMD, Median (IQR) [Missing] | 6.0 (3.0 to 8.0) [0.0%] | 5.0 (3.0 to 8.0) [0.0%] | 6.0 (3.0 to 8.0) [0.1%] |
| Practice size, Mean (SD) | 8386.4 (5580.9) | 8370.0 (5569.6) | 8368.5 (5585.9) |
| Practice age, Median (IQR) | 41.3 (38.0 to 44.3) | 41.3 (38.0 to 44.3) | 41.3 (38.0 to 44.3) |
| Male, Count (%) | 452072 (51.5) | 954313 (57.2) | 768252 (43.6) |
| Age, Median (IQR) | 66.0 (56.0 to 75.2) | 71.0 (62.0 to 79.0) | 73.0 (65.0 to 81.0) |
| COVID-19 infection, Count (%) | 57782 (6.6) | 101699 (6.1) | 116511 (6.6) |
| COVID-19 hospital, Count (%) | 12946 (1.5) | 33424 (2.0) | 41011 (2.3) |
| COVID-19 ICU, Count (%) | 1444 (0.2) | 3698 (0.2) | 3333 (0.2) |
| COVID-19 NIV, Count (%) | 2099 (0.2) | 5650 (0.3) | 5498 (0.3) |
| COVID-19 IMV, Count (%) | 808 (0.1) | 1958 (0.1) | 1727 (0.1) |
| COVID-19 death, Count (%) | 5457 (0.6) | 14422 (0.9) | 21921 (1.2) |

ACE: angiotensin converting enzyme inhibitor monotherapy; ACEOAH: angiotensin converting enzyme inhibitor and other antihypertensives; OAH: other antihypertensive monotherapy; Eth.: ethnicity; BMI: body mass index; SD: standard deviation; SBP: systolic blood pressure; PPIs: proton pump inhibitors; NSAIDs: non-steroidal anti-inflammatory drugs; immunosup.: immunosuppressants; IMD: Index of Multiple Deprivation; IQR: interquartile range; ICU: intensive care unit admission; NIV: non-invasive ventilation; IMV: invasive mechanical ventilation

| Characteristic | AII | AIIOAH | OAH |
|---|---|---|---|
| N | 437918 | 876011 | 1763418 |
| Eth., Missing (%) | 2083 (0.5) | 3684 (0.4) | 8815 (0.5) |
| Eth., Asian or Asian British (%) | 31131 (7.1) | 64045 (7.3) | 88837 (5.0) |
| Eth., Black or Black British (%) | 6557 (1.5) | 29095 (3.3) | 70527 (4.0) |
| Eth., Mixed (%) | 2680 (0.6) | 7091 (0.8) | 14974 (0.8) |
| Eth., Other Ethnic Groups (%) | 5637 (1.3) | 10527 (1.2) | 19745 (1.1) |
| Eth., Unknown (%) | 6104 (1.4) | 10793 (1.2) | 24865 (1.4) |
| Eth., White (%) | 383726 (87.6) | 750776 (85.7) | 1535655 (87.1) |
| BMI, Mean (SD) [Missing] | 29.9 (6.1) [7.0%] | 30.6 (6.2) [6.4%] | 28.7 (5.9) [8.5%] |
| Ever smoker, Count (%) | 131810 (30.1) | 275573 (31.5) | 594618 (33.7) |
| Ever alcohol, Count (%) | 420255 (96.0) | 847104 (96.7) | 1688831 (95.8) |
| Diabetes, Count (%) | 99080 (22.6) | 264582 (30.2) | 312026 (17.7) |
| Pregnancy, Count (%) | 35 (0.0) | 34 (0.0) | 998 (0.1) |
| SBP, Mean (SD) [Missing] | 137.5 (13.4) [62.5%] | 137.8 (14.5) [61.4%] | 137.5 (14.0) [63.1%] |
| Consultation rate, Mean (SD) | 9.5 (5.7) | 10.9 (6.9) | 10.1 (6.9) |
| Regular medicines, Mean (SD) | 4.0 (3.4) | 6.1 (3.9) | 4.6 (3.7) |
| PPIs, Count (%) | 115875 (26.5) | 287347 (32.8) | 480338 (27.2) |
| NSAIDs, Count (%) | 12099 (2.8) | 22922 (2.6) | 49156 (2.8) |
| Corticosteroids, Count (%) | 9552 (2.2) | 19488 (2.2) | 44902 (2.5) |
| Other immunosup., Count (%) | 4616 (1.1) | 10599 (1.2) | 21109 (1.2) |
| Antiplatelet agents, Count (%) | 55286 (12.6) | 208487 (23.8) | 290480 (16.5) |
| Oral anticoagulants, Count (%) | 18878 (4.3) | 104205 (11.9) | 173149 (9.8) |
| Lipid regulating drugs, Count (%) | 178641 (40.8) | 484434 (55.3) | 764103 (43.3) |
| Insulin, Count (%) | 9703 (2.2) | 31714 (3.6) | 27830 (1.6) |
| Sulphonylurea, Count (%) | 17373 (4.0) | 51288 (5.9) | 46724 (2.6) |
| Metformin, Count (%) | 55202 (12.6) | 152347 (17.4) | 142410 (8.1) |
| Other diabetic drugs, Count (%) | 27451 (6.3) | 73125 (8.3) | 64685 (3.7) |
| Heart failure, Count (%) | 8514 (1.9) | 58118 (6.6) | 65865 (3.7) |
| Renal impairment, Count (%) | 111969 (25.6) | 304016 (34.7) | 476563 (27.0) |
| IMD, Median (IQR) [Missing] | 6.0 (4.0 to 8.0) [0.1%] | 6.0 (3.0 to 8.0) [0.0%] | 6.0 (3.0 to 8.0) [0.1%] |
| Practice size, Mean (SD) | 8410.6 (5572.8) | 8389.4 (5579.0) | 8368.5 (5585.9) |
| Practice age, Median (IQR) | 41.4 (38.1 to 44.3) | 41.4 (38.0 to 44.3) | 41.3 (38.0 to 44.3) |
| Male, Count (%) | 182712 (41.7) | 409120 (46.7) | 768252 (43.6) |
| Age, Median (IQR) | 70.0 (60.0 to 78.0) | 73.0 (64.2 to 80.0) | 73.0 (65.0 to 81.0) |
| COVID-19 infection, Count (%) | 27773 (6.3) | 55157 (6.3) | 116511 (6.6) |
| COVID-19 hospital, Count (%) | 6958 (1.6) | 18855 (2.2) | 41011 (2.3) |
| COVID-19 ICU, Count (%) | 780 (0.2) | 2209 (0.3) | 3333 (0.2) |
| COVID-19 NIV, Count (%) | 1157 (0.3) | 3364 (0.4) | 5498 (0.3) |
| COVID-19 IMV, Count (%) | 413 (0.1) | 1153 (0.1) | 1727 (0.1) |
| COVID-19 death, Count (%) | 2891 (0.7) | 7928 (0.9) | 21921 (1.2) |

AII: angiotensin receptor blocker monotherapy; AIIOAH: angiotensin receptor blocker and other antihypertensives; OAH: other antihypertensive monotherapy; Eth.: ethnicity; BMI: body mass index; SD: standard deviation; SBP: systolic blood pressure; PPIs: proton pump inhibitors; NSAIDs: non-steroidal anti-inflammatory drugs; immunosup.: immunosuppressants; IMD: Index of Multiple Deprivation; IQR: interquartile range; ICU: intensive care unit admission; NIV: non-invasive ventilation; IMV: invasive mechanical ventilation

### Supplementary Table 3: Patient characteristics in Wales

| Characteristic | ACE | ACEOAH | OAH |
| --- | --- | --- | --- |
| N | 76708 | 137378 | 147646 |
| Eth., Asian or Asian British (%) | 750 (1.0) | 934 (0.7) | 1080 (0.7) |
| Eth., Black or Black British (%) | 121 (0.2) | 271 (0.2) | 456 (0.3) |
| Eth., Missing (%) | 10596 (13.8) | 17444 (12.7) | 17738 (12.0) |
| Eth., Mixed (%) | 1734 (2.3) | 3348 (2.4) | 4342 (2.9) |
| Eth., Other Ethnic Groups (%) | 167 (0.2) | 221 (0.2) | 264 (0.2) |
| Eth., White (%) | 63340 (82.6) | 115160 (83.8) | 123766 (83.8) |
| IMD, Median (IQR) [Missing] | 3.0 (2.0 to 4.0) [4.4%] | 3.0 (2.0 to 4.0) [4.1%] | 3.0 (2.0 to 4.0) [4.5%] |
| BMI, Mean (SD) [Missing] | 30.7 (6.6) [10.0%] | 30.8 (6.5) [8.6%] | 28.9 (6.1) [12.0%] |
| Ever smoker, Count (%) | 27035 (35.2) | 50521 (36.8) | 48070 (32.6) |
| Ever alcohol, Count (%) | 44189 (57.6) | 81011 (59.0) | 81831 (55.4) |
| Diabetes, Count (%) | 19987 (26.1) | 38509 (28.0) | 22550 (15.3) |
| Pregnancy, Count (%) | 42 (0.1) | 32 (0.0) | 161 (0.1) |
| Consultation rate, Mean (SD) | 13.9 (9.0) | 15.3 (9.7) | 15.5 (10.2) |
| Regular medicines, Mean (SD) | 4.7 (3.7) | 6.7 (3.9) | 5.3 (3.8) |
| PPIs, Count (%) | 20081 (26.2) | 44393 (32.3) | 46956 (31.8) |
| NSAIDs, Count (%) | 3257 (4.2) | 4569 (3.3) | 5972 (4.0) |
| Corticosteroids, Count (%) | 1968 (2.6) | 3580 (2.6) | 5427 (3.7) |
| Other immunosup., Count (%) | 820 (1.1) | 1653 (1.2) | 1889 (1.3) |
| Antiplatelet agents, Count (%) | 12206 (15.9) | 42273 (30.8) | 30769 (20.8) |
| Oral anticoagulants, Count (%) | 3260 (4.2) | 18158 (13.2) | 18918 (12.8) |
| Lipid regulating drugs, Count (%) | 35016 (45.6) | 84629 (61.6) | 65791 (44.6) |
| Insulin, Count (%) | 3433 (4.5) | 5510 (4.0) | 3024 (2.0) |
| Sulphonylurea, Count (%) | 4655 (6.1) | 8386 (6.1) | 3877 (2.6) |
| Metformin, Count (%) | 13991 (18.2) | 25145 (18.3) | 11431 (7.7) |
| Other diabetic drugs, Count (%) | 7589 (9.9) | 12866 (9.4) | 5792 (3.9) |
| Heart failure, Count (%) | 1983 (2.6) | 12781 (9.3) | 6355 (4.3) |
| Renal impairment, Count (%) | 16682 (21.7) | 42551 (31.0) | 43339 (29.4) |
| SBP, Mean (SD) [Missing] | 136.4 (13.1) [6.4%] | 136.2 (14.5) [5.1%] | 136.0 (14.2) [7.0%] |
| Practice size, Mean (SD) [Missing] | 10840.1 (4876.0) [0.0%] | 10904.8 (4941.2) [0.0%] | 10923.5 (4885.5) [0.0%] |
| Practice age, Median (IQR) | 42.0 (40.0 to 44.0) | 42.0 (40.0 to 44.0) | 42.0 (40.0 to 44.0) |
| Male, Count (%) | 40690 (53.0) | 81481 (59.3) | 65951 (44.7) |
| Age, Median (IQR) | 63.8 (54.3 to 73.7) | 69.7 (60.5 to 77.4) | 72.3 (63.5 to 80.0) |
| COVID-19 infection, Count (%) | 3976 (5.2) | 6110 (4.4) | 6587 (4.5) |
| COVID-19 hospital, Count (%) | 837 (1.1) | 2018 (1.5) | 2418 (1.6) |
| COVID-19 death, Count (%) | 338 (0.4) | 834 (0.6) | 1110 (0.8) |
| COVID-19 ICU, Count (%) | 53 (0.1) | 125 (0.1) | 110 (0.1) |
| COVID-19 NIV, Count (%) | 30 (0.0) | 71 (0.1) | 61 (0.0) |
| COVID-19 IMV, Count (%) | 42 (0.1) | 93 (0.1) | 80 (0.1) |

ACE: angiotensin converting enzyme inhibitor monotherapy; ACEOAH: angiotensin converting enzyme inhibitor and other antihypertensives; OAH: other antihypertensive monotherapy; Ethn.: ethnicity; BMI: body mass index; SD: standard deviation; SBP: systolic blood pressure; PPIs: proton pump inhibitors; NSAIDs: non-steroidal anti-inflammatory drugs; immunosup.: immunosuppressants; IMD: Index of Multiple Deprivation; IQR: interquartile range; ICU: intensive care unit admission; NIV: non-invasive ventilation; IMV: invasive mechanical ventilation

| Characteristic | AII | AIIOAH | OAH |
| --- | --- | --- | --- |
| N | 28066 | 56008 | 147646 |
| Eth., Asian or Asian British (%) | 391 (1.4) | 612 (1.1) | 1080 (0.7) |
| Eth., Black or Black British (%) | 42 (0.1) | 156 (0.3) | 456 (0.3) |
| Eth., Missing (%) | 3612 (12.9) | 6489 (11.6) | 17738 (12.0) |
| Eth., Mixed (%) | 763 (2.7) | 1528 (2.7) | 4342 (2.9) |
| Eth., Other Ethnic Groups (%) | 95 (0.3) | 105 (0.2) | 264 (0.2) |
| Eth., White (%) | 23163 (82.5) | 47118 (84.1) | 123766 (83.8) |
| IMD, Median (IQR) [Missing] | 3.0 (2.0 to 4.0) [4.4%] | 3.0 (2.0 to 4.0) [4.4%] | 3.0 (2.0 to 4.0) [4.5%] |
| BMI, Mean (SD) [Missing] | 30.8 (6.5) [9.5%] | 31.1 (6.3) [8.1%] | 28.9 (6.1) [12.0%] |
| Ever smoker, Count (%) | 7662 (27.3) | 15775 (28.2) | 48070 (32.6) |
| Ever alcohol, Count (%) | 16153 (57.6) | 33101 (59.1) | 81831 (55.4) |
| Diabetes, Count (%) | 6383 (22.7) | 15391 (27.5) | 22550 (15.3) |
| Pregnancy, Count (%) | 10 (0.0) | 14 (0.0) | 161 (0.1) |
| Consultation rate, Mean (SD) | 14.9 (9.2) | 16.5 (10.1) | 15.5 (10.2) |
| Regular medicines, Mean (SD) | 4.9 (3.7) | 7.0 (4.0) | 5.3 (3.8) |
| PPIs, Count (%) | 8689 (31.0) | 20773 (37.1) | 46956 (31.8) |
| NSAIDs, Count (%) | 1153 (4.1) | 1951 (3.5) | 5972 (4.0) |
| Corticosteroids, Count (%) | 961 (3.4) | 1871 (3.3) | 5427 (3.7) |
| Other immunosup., Count (%) | 332 (1.2) | 722 (1.3) | 1889 (1.3) |
| Antiplatelet agents, Count (%) | 4311 (15.4) | 15525 (27.7) | 30769 (20.8) |
| Oral anticoagulants, Count (%) | 1416 (5.0) | 8303 (14.8) | 18918 (12.8) |
| Lipid regulating drugs, Count (%) | 11935 (42.5) | 32408 (57.9) | 65791 (44.6) |
| Insulin, Count (%) | 974 (3.5) | 2339 (4.2) | 3024 (2.0) |
| Sulphonylurea, Count (%) | 1308 (4.7) | 3159 (5.6) | 3877 (2.6) |
| Metformin, Count (%) | 4033 (14.4) | 9552 (17.1) | 11431 (7.7) |
| Other diabetic drugs, Count (%) | 2241 (8.0) | 5036 (9.0) | 5792 (3.9) |
| Heart failure, Count (%) | 895 (3.2) | 6299 (11.2) | 6355 (4.3) |
| Renal impairment, Count (%) | 7883 (28.1) | 21784 (38.9) | 43339 (29.4) |
| SBP, Mean (SD) [Missing] | 137.3 (13.1) [5.6%] | 137.1 (15.0) [4.8%] | 136.0 (14.2) [7.0%] |
| Practice size, Mean (SD) [Missing] | 10962.1 (4874.1) [0.0%] | 11013.3 (4908.8) [0.0%] | 10923.5 (4885.5) [0.0%] |
| Practice age, Median (IQR) | 42.0 (40.0 to 44.0) | 42.0 (40.0 to 44.0) | 42.0 (40.0 to 44.0) |
| Male, Count (%) | 11894 (42.4) | 26961 (48.1) | 65951 (44.7) |
| Age, Median (IQR) | 68.3 (58.1 to 76.8) | 72.1 (63.6 to 79.2) | 72.3 (63.5 to 80.0) |
| COVID-19 infection, Count (%) | 1394 (5.0) | 2444 (4.4) | 6587 (4.5) |
| COVID-19 hospital, Count (%) | 349 (1.2) | 812 (1.4) | 2418 (1.6) |
| COVID-19 death, Count (%) | 122 (0.4) | 337 (0.6) | 1110 (0.8) |
| COVID-19 ICU, Count (%) | 20 (0.1) | 51 (0.1) | 110 (0.1) |
| COVID-19 NIV, Count (%) | 11 (0.0) | 33 (0.1) | 61 (0.0) |
| COVID-19 IMV, Count (%) | 17 (0.1) | 39 (0.1) | 80 (0.1) |

AII: angiotensin receptor blocker monotherapy; AIIOAH: angiotensin receptor blocker and other antihypertensives; OAH: other antihypertensive monotherapy; Ethn.: ethnicity; BMI: body mass index; SD: standard deviation; SBP: systolic blood pressure; PPIs: proton pump inhibitors; NSAIDs: non-steroidal anti-inflammatory drugs; immunosup.: immunosuppressants; IMD: Index of Multiple Deprivation; IQR: interquartile range; ICU: intensive care unit admission; NIV: non-invasive ventilation; IMV: invasive mechanical ventilation

### Supplementary Figure 1

Estimates for individuals prescribed angiotensin converting enzyme inhibitors and any other antihypertensive drugs versus other antihypertensive monotherapy

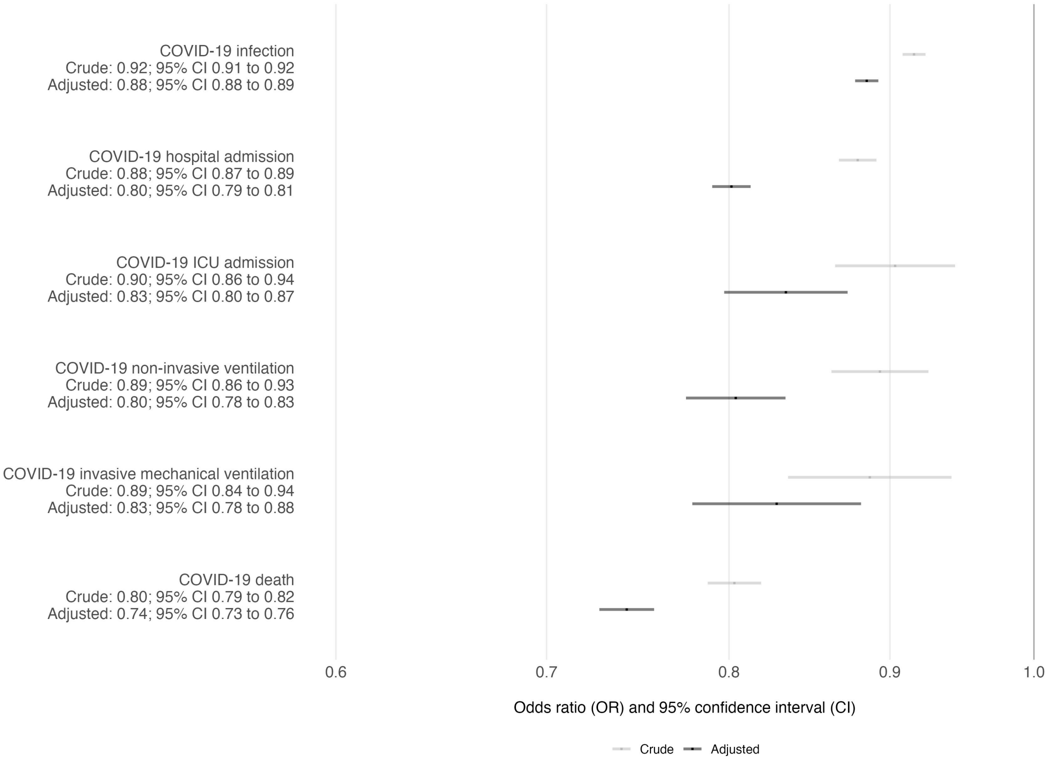


In this plot, ‘crude’ refers to the multivariable logistic regression with adjustment for age and sex only and ‘adjusted’ refers to the multivariable logistic regression with adjustment for all covariates (see: Covariates) including a property score. Estimates marked * are for England only.

### Supplementary Figure 2

Estimates for individuals prescribed angiotensin receptor blockers and any other antihypertensive drugs versus other antihypertensive monotherapy

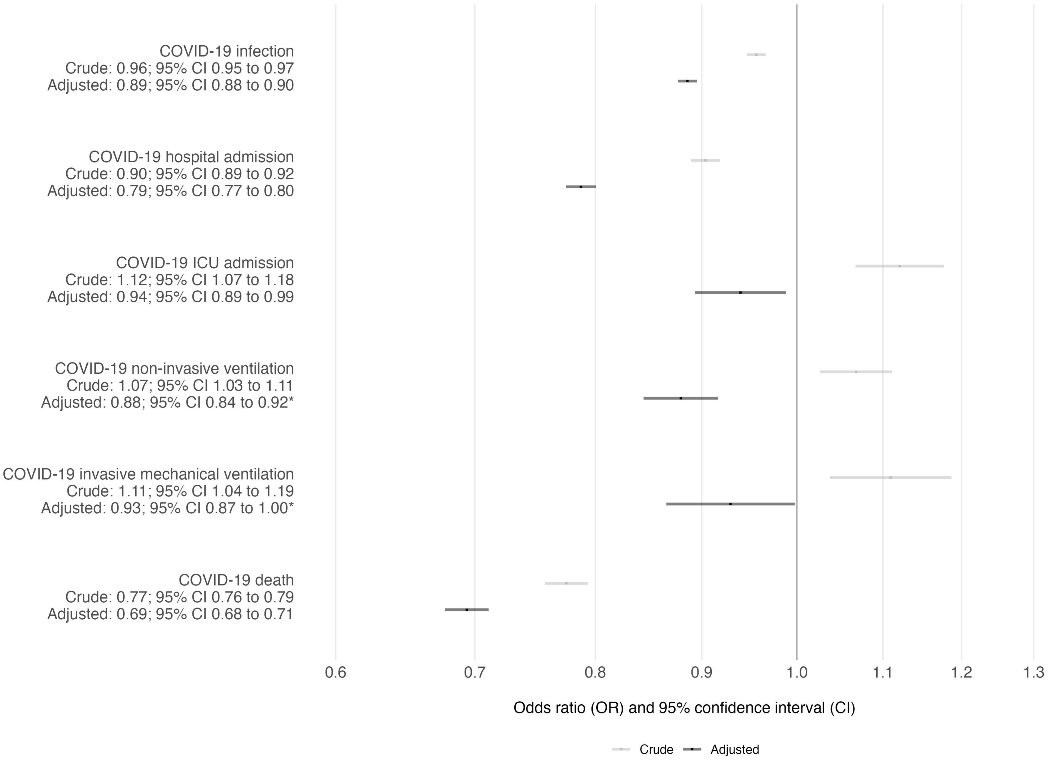



In this plot, ‘crude’ refers to the multivariable logistic regression with adjustment for age and sex only and ‘adjusted’ refers to the multivariable logistic regression with adjustment for all covariates (see: Covariates) including a property score. Estimates marked * are for England only.

### Supplementary Figure 3

Estimates for individuals prescribed angiotensin converting enzyme inhibitors and any other antihypertensive drugs versus angiotensin receptor blockers and any other antihypertensive drugs

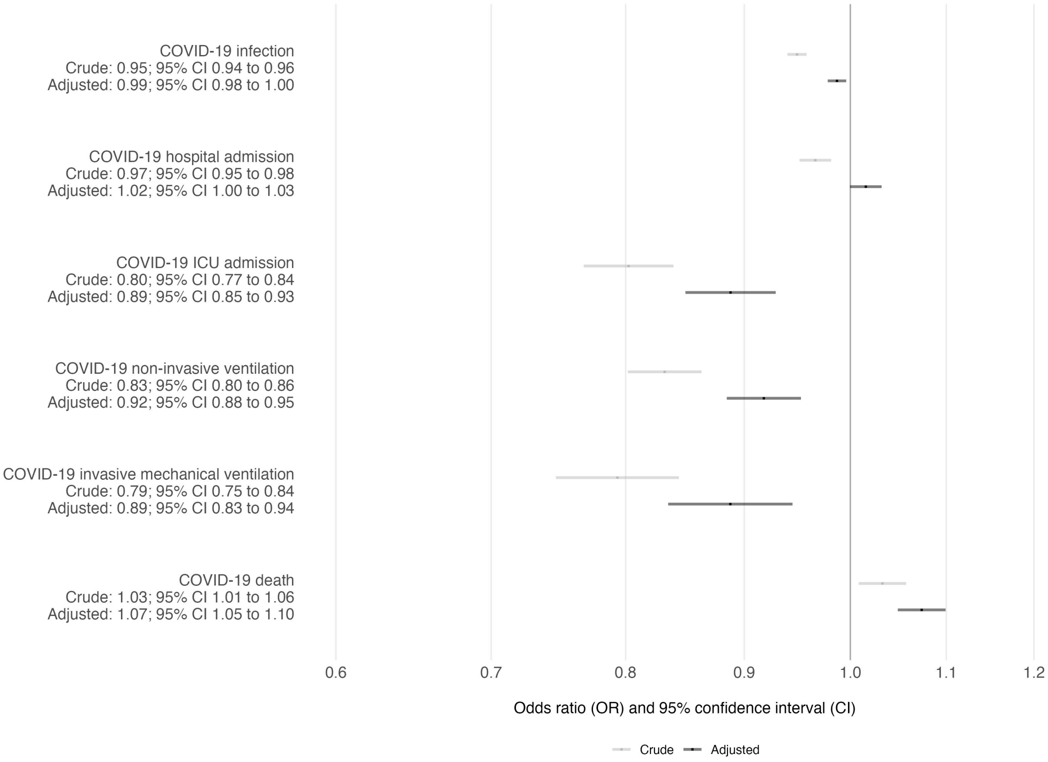


In this plot, ‘crude’ refers to the multivariable logistic regression with adjustment for age and sex only and ‘adjusted’ refers to the multivariable logistic regression with adjustment for all covariates (see: Covariates) including a property score. Estimates marked * are for England only.

### Supplementary Figure 4

Estimates for individuals prescribed renin-angiotensin system drug monotherapy versus other antihypertensive monotherapy

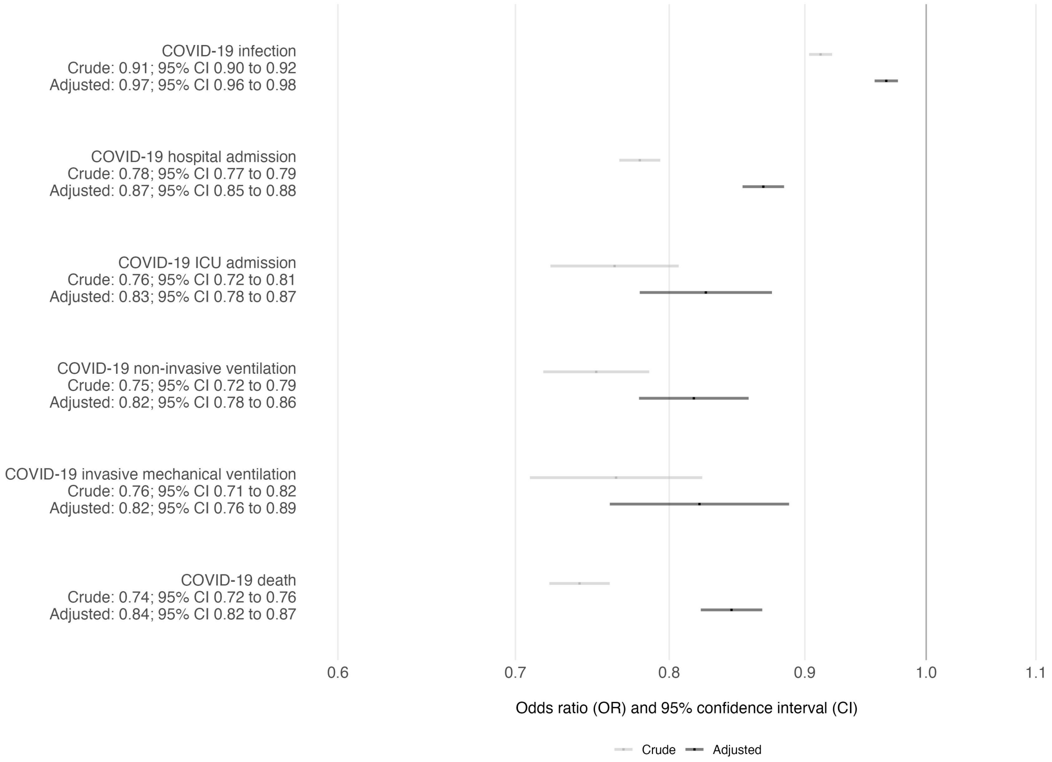


In this plot, ‘crude’ refers to the multivariable logistic regression with adjustment for age and sex only and ‘adjusted’ refers to the multivariable logistic regression with adjustment for all covariates (see: Covariates) including a property score. Estimates marked * are for England only.

### Supplementary Figure 5

Estimates for individuals prescribed angiotensin converting enzyme inhibitor monotherapy versus other antihypertensive monotherapy

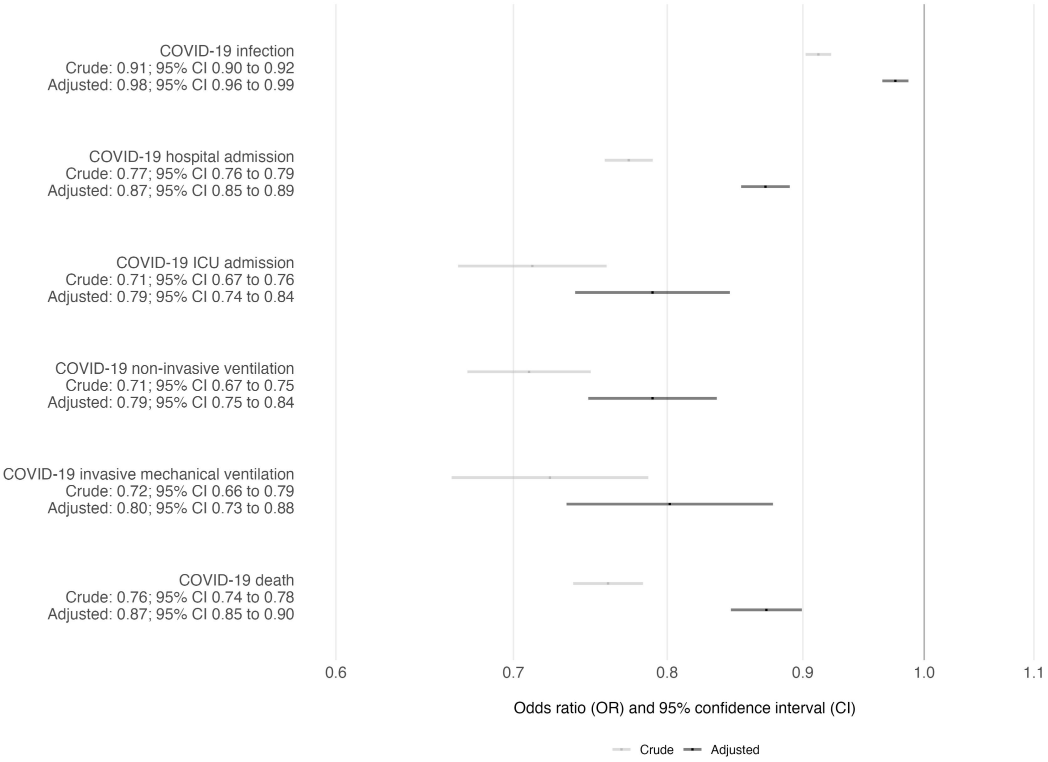


In this plot, ‘crude’ refers to the multivariable logistic regression with adjustment for age and sex only and ‘adjusted’ refers to the multivariable logistic regression with adjustment for all covariates (see: Covariates) including a property score. Estimates marked * are for England only.

### Supplementary Figure 6

Estimates for individuals prescribed angiotensin receptor blockers monotherapy versus other antihypertensive monotherapy

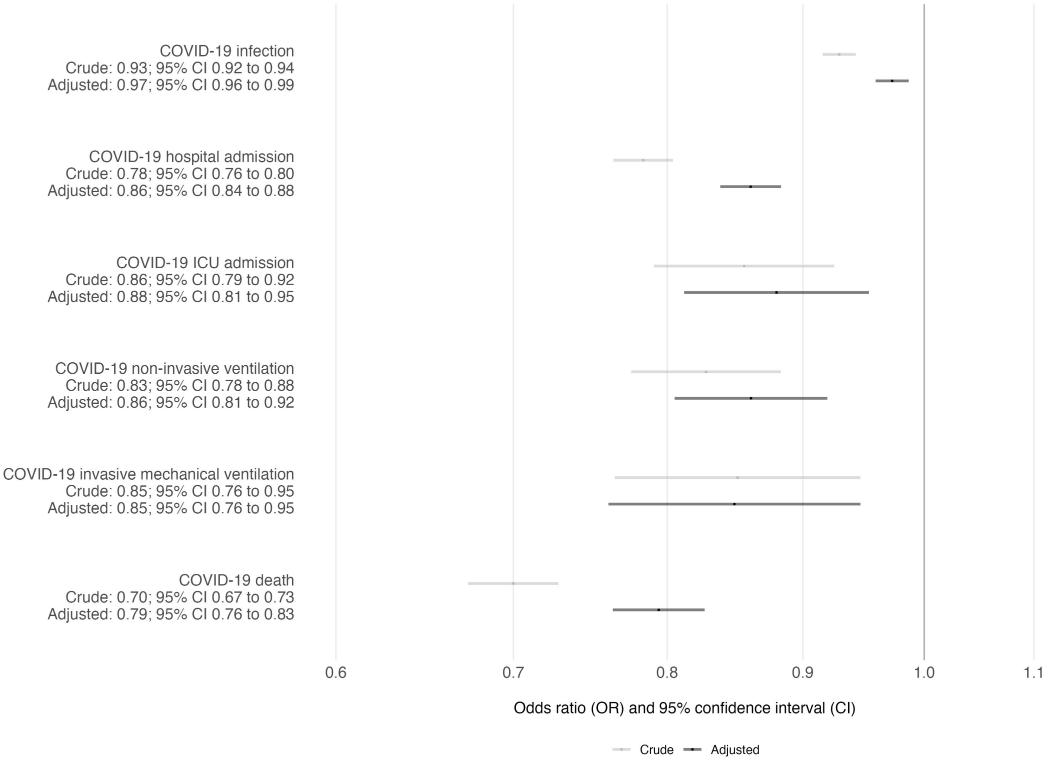



In this plot, ‘crude’ refers to the multivariable logistic regression with adjustment for age and sex only and ‘adjusted’ refers to the multivariable logistic regression with adjustment for all covariates (see: Covariates) including a property score. Estimates marked * are for England only.

### Supplementary Figure 7

Estimates for individuals prescribed angiotensin converting enzyme inhibitors monotherapy versus angiotensin receptor blockers monotherapy

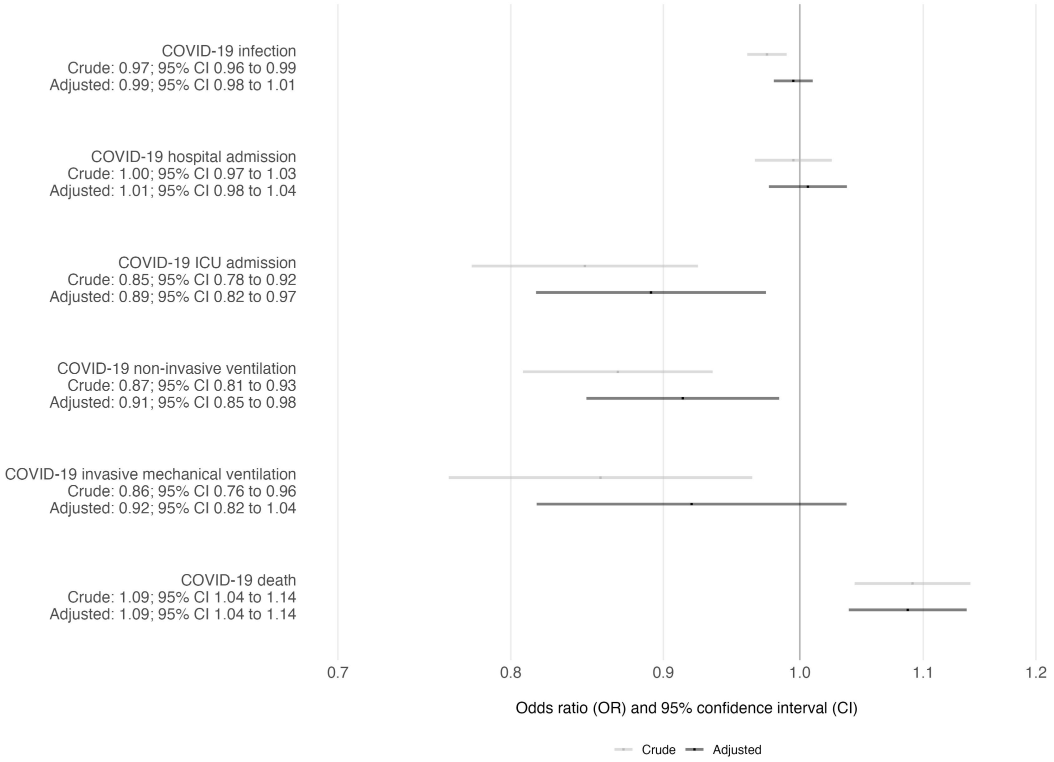


In this plot, ‘crude’ refers to the multivariable logistic regression with adjustment for age and sex only and ‘adjusted’ refers to the multivariable logistic regression with adjustment for all covariates (see: Covariates) including a property score. Estimates marked * are for England only.

### Supplementary Figure 8

Estimates for individuals prescribed renin-angiotensin system drugs and any other antihypertensive drugs versus other antihypertensive monotherapy with new user design

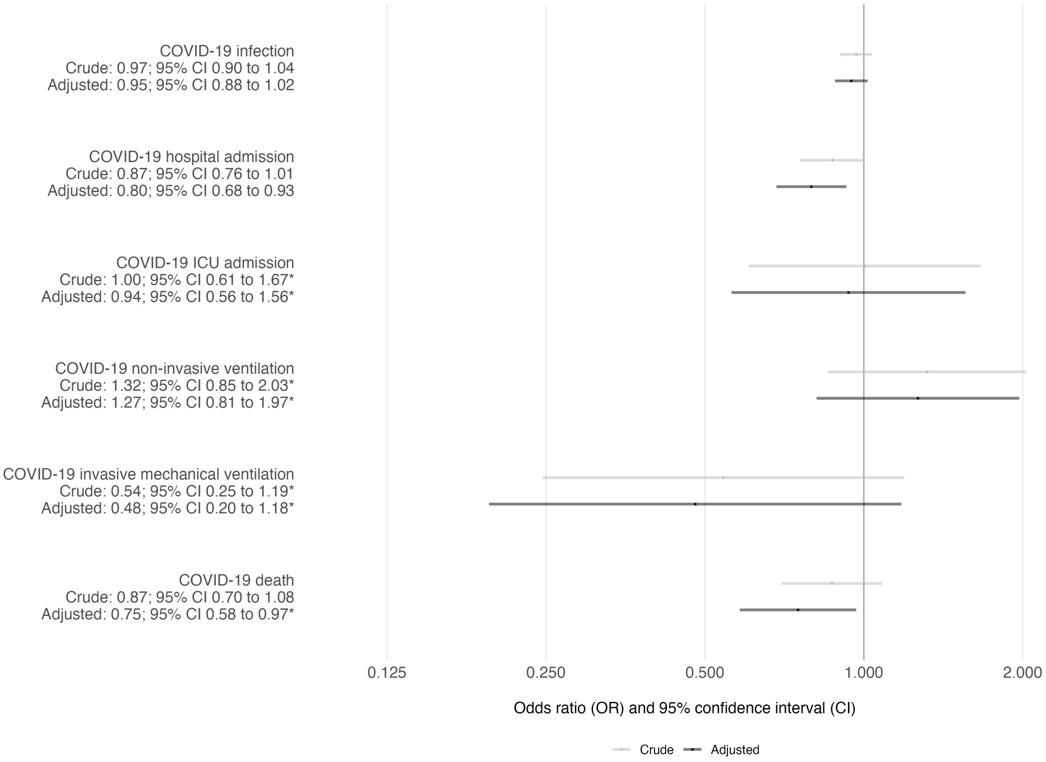



In this plot, ‘crude’ refers to the multivariable logistic regression with adjustment for age and sex only and ‘adjusted’ refers to the multivariable logistic regression with adjustment for all covariates (see: Covariates) including a property score. Estimates marked * are for England only.

### Supplementary Figure 9

Estimates for individuals prescribed renin-angiotensin system drugs and any other antihypertensive drugs versus other antihypertensive monotherapy, restricted to the ‘White’ ethnic group

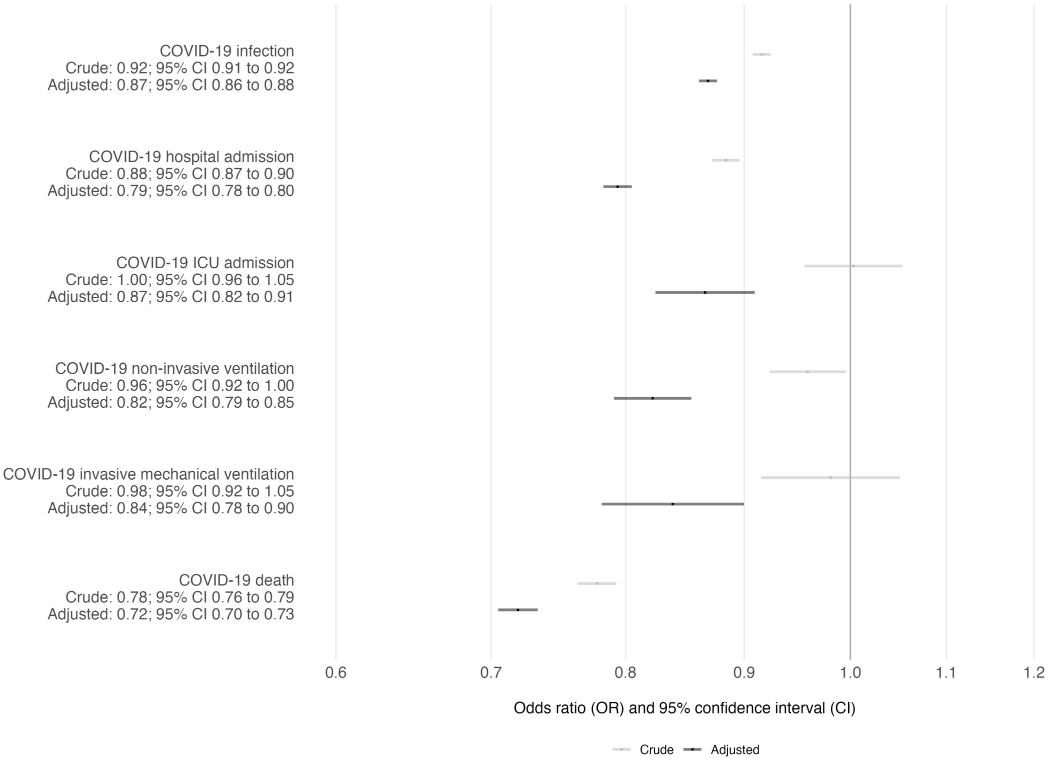


In this plot, ‘crude’ refers to the multivariable logistic regression with adjustment for age and sex only and ‘adjusted’ refers to the multivariable logistic regression with adjustment for all covariates (see: Covariates) including a property score. Estimates marked * are for England only.

### Supplementary Figure 10

Estimates for individuals prescribed renin-angiotensin system drugs and any other antihypertensive drugs versus other antihypertensive monotherapy, restricted to the ‘Black or Black British’ ethnic group

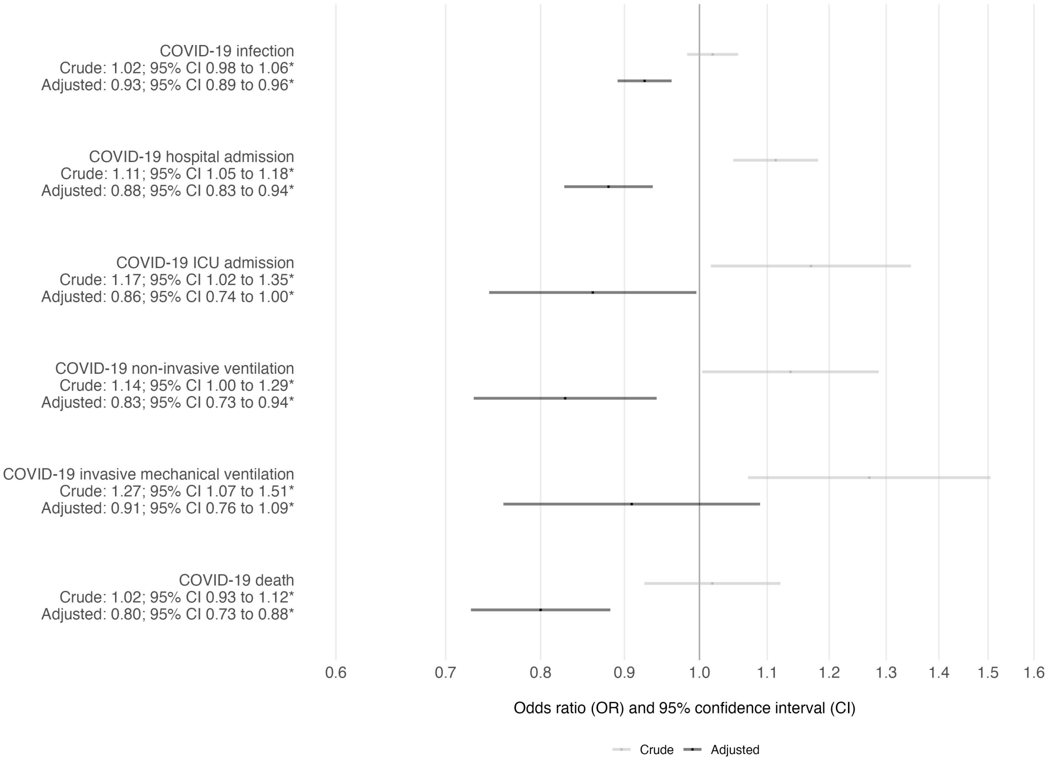


In this plot, ‘crude’ refers to the multivariable logistic regression with adjustment for age and sex only and ‘adjusted’ refers to the multivariable logistic regression with adjustment for all covariates (see: Covariates) including a property score. Estimates marked * are for England only.

### Supplementary Figure 11

Estimates for individuals prescribed renin-angiotensin system drugs and any other antihypertensive drugs versus other antihypertensive monotherapy, restricted to the ‘all other ethnicities’ ethnic group

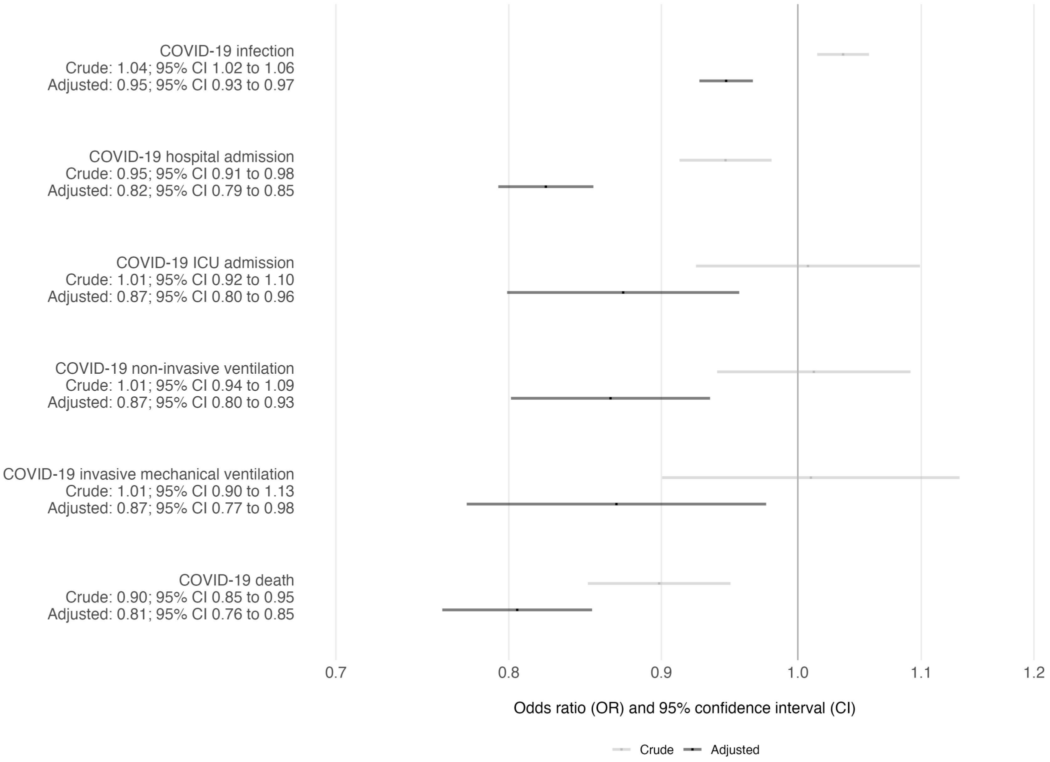


In this plot, ‘crude’ refers to the multivariable logistic regression with adjustment for age and sex only and ‘adjusted’ refers to the multivariable logistic regression with adjustment for all covariates (see: Covariates) including a property score. Estimates marked * are for England only.

### Supplementary Figure 12

Estimates for individuals prescribed renin-angiotensin system drugs and any other antihypertensive drugs versus other antihypertensive monotherapy, restricted to the patients without contraindications

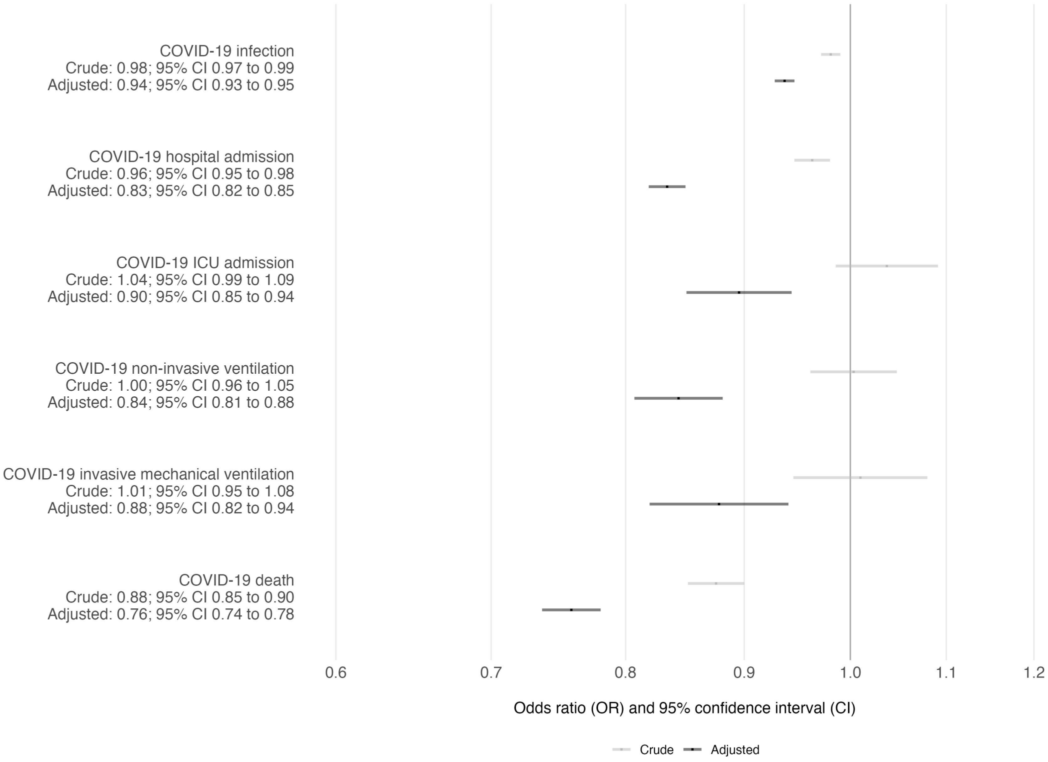



In this plot, ‘crude’ refers to the multivariable logistic regression with adjustment for age and sex only and ‘adjusted’ refers to the multivariable logistic regression with adjustment for all covariates (see: Covariates) including a property score. Estimates marked * are for England only.
